# Modelling RSV transmission dynamics and impact of immunisation in the tropical north of Western Australia

**DOI:** 10.64898/2026.12.07.26369904

**Authors:** Fiona Giannini, Alexandra B. Hogan, Belyanew Taye, Christopher C Blyth, Kathryn Glass, Hannah C. Moore, the RISE investigator team

**Affiliations:** Wesfarmers Centre of Vaccine and Infectious Diseases, The Kids Research Institute Australia, University of Western Australia, 15 Hospital Ave, Nedlands WA 6009, Australia; National Centre for Epidemiology and Population Health, The Australian National University, 62 Mills Rd, The Australian National University, Acton ACT 2601, Australia; School of Population Health, Faculty of Medicine and Health, UNSW Sydney, Sydney NSW 2052, Australia; School of Population Health, Curtin University, Perth WA 6002, Australia; Department of Infectious Diseases, Perth Children’s Hospital, WA, Australia; School of Medicine, University of Western Australia; Department of Microbiology, PathWest Laboratory Medicine, QEII Medical Centre, Nedlands WA 6009, Australia

## Abstract

**Introduction:** Respiratory syncytial virus (RSV) activity in tropical northern Western Australia (WA) exhibits less predictable seasonality than in temperate regions where epidemics typically coincide with winter. Variability in epidemic timing and magnitude presents challenges for the design and evaluation of RSV prevention programs. Since 2025, Australia has implemented a hybrid RSV infant immunisation program comprising maternal RSVpreF vaccination and nirsevimab. In WA, nirsevimab is available year-round in the Kimberley and Pilbara to align with local RSV epidemiology.

**Methods:** We developed an age-structured dynamic transmission model calibrated to RSV-hospitalisation time series derived from linked administrative data for children under 5 years in northern WA. The model was stratified to account for the higher disease burden experienced by Aboriginal and/or Torres Strait Islander children. Using observed 2025/2026 coverage of RSVpreF and nirsevimab, we evaluated program impact under alternative assumptions regarding the timing and magnitude of seasonal RSV activity.

**Results:** Although annual epidemics occur in tropical northern WA, there is substantial variability in timing and magnitude. Under an average seasonal assumption, the model predicted a 45-49% reduction in RSV-hospitalisations in infants <3 months, and an approximately 25% reduction in 3-to-6-month olds. The predicted reduction in hospitalisations of infants aged <3 months decreased to 35-39% under the assumption of low-seasonality, and increased to 62-65% when high-seasonality was assumed. Slight seasonality in nirsevimab uptake resulted in greater reductions in hospitalisations when epidemic peaks occurred later in the year.

**Conclusion:** Scenario analysis supports the use of a year-round infant RSV immunisation program in northern WA. However, program benefits are likely to vary yearly depending on the timing and intensity of epidemics, and some older infants may be unprotected when first exposed to peak RSV activity. This study provides region-specific evidence to inform RSV prevention planning and a framework for future evaluations in similar settings.

## Introduction

Respiratory syncytial virus (RSV) is a leading cause of respiratory infection globally, with the greatest burden in infants and young children, the elderly, and those of all ages that are immunocompromised or have medical comorbidities [1–4]. Worldwide there is evidence that climate influences RSV epidemiology [5–7]. In Australia, annual epidemics typically coincide with the winter months in temperate regions, while transmission occurs year-round in the tropics [8–10]. Western Australia (WA) is a large state comprising multiple climatic regions, including the temperate region in the south encompassing the population-dense state capital of Perth, and the sparsely populated tropical Kimberley and Pilbara regions in the north. Additionally, northern WA has a large Aboriginal and/or Torres Strait Islander population (herein referred to as Aboriginal as the accepted term in WA), a group that has a disproportionately high burden of severe RSV disease with hospitalisation rates approximately double those of non-Aboriginal infants [11]. Understanding the diversity of RSV epidemiology in WA is essential to developing an equitable RSV prevention program.

Since 2023, increasing access to two highly effective RSV-prevention products, a maternal vaccine RSVpreF (Abrsyvo®; Pfizer) and a long-acting humanised monoclonal antibody, nirsevimab (Beyfortus®;Sanofi), has reduced RSV hospitalisation burden globally [12,13], although impact of these immunisations is not yet fully realised across all population subgroups. The countries that have RSV immunisation programs are predominantly high income countries, and these newly implemented programs could be improved by higher coverage and potentially broader eligibility [12,13]. In Australia, the fully funded maternal vaccine has been available to pregnant women from 28 weeks gestation since February 2025, with inclusion on the National Immunisation Program [14]. The infant immunisation, nirsevimab, is funded by state and territory governments, with eligibility criteria varying by jurisdictions [15].

WA has the broadest nirsevimab program in Australia, with eligibility depending not only on age and medical risk factors, but also on geography, recognising the significant differences in RSV epidemiology between the southern and northern regions of the state. In WA, since the introduction of a universal infant RSV program in 2024, nirsevimab can be accessed seasonally in southern WA, and year-round in northern WA, with the provision of two nirsevimab doses at least 6 months apart for Aboriginal children under 2 years of age [15]. Although year-round access to nirsevimab may provide effective protection of infants, this approach may be suboptimal if RSV circulation exhibits any seasonality, as protection could wane before seasonal peaks in infection occur, leaving infants unprotected during their first exposure to high levels of RSV transmission.

In this study, we aim to use a dynamic compartmental model to explore the impact of the current RSV immunisation program in northern WA under alternative assumptions regarding the timing of seasonal RSV activity. Transmission models of RSV have been developed previously but have predominantly focused on temperate settings where RSV seasons are more predictable. As the program in northern WA has only recently been implemented and RSV epidemiology is highly variable in this region, observational data alone cannot yet provide a robust assessment of program effectiveness. To capture the variability in the RSV season in northern WA, we use a calibration approach that allows epidemic magnitude and timing to vary over sequential years. The model structure is stratified by Indigenous status, enabling the higher risk of severe RSV in the Aboriginal population to be explicitly represented. Using the model, we evaluate the WA RSV immunisation program in the Kimberley and Pilbara under observed coverage levels of the maternal RSV vaccine and nirsevimab for Aboriginal and non-Aboriginal children.

## Methods

### Setting and predicted time series

WA is the largest state in Australia by area, covering the western third of the country with a population of over 3 million mostly residing in the southwest where the state capital city of Perth is located [16]. The Kimberley and Pilbara regions in the north of the state have a combined population of around 90,000 and consist largely of rural and remote communities with economies strongly influenced by mining activity [17–20]. Over 26% of the combined population are Aboriginal, markedly higher than both the state and national percentage of 3%, and the combined regions have a higher proportion of children under 5 years of age than the state average (approximately 8% compared to 6%) [17–19]. RSV seasonality varies with latitude across WA, with RSV epidemics typically occurring annually with consistent peaks in the winter months (June to August) in the southwest temperate climatic region. In the subtropical and tropical Kimberley and Pilbara region, although a seasonal cycle is evident, RSV activity is more erratic with higher variability in timing and magnitude of peak infections [21].

The RSV transmission model developed in this study is calibrated to predicted time series of RSV-hospitalisations in the Kimberley and Pilbara of children under 5 years from 1 January 2015 to 31 December 2019 (see Figure S1). The statistical predictive models, described in Taye et al. [22], were developed through analysis of data from the WA Respiratory Infections Linked Data Platform [23]. The Platform is a population-based birth cohort formed through individual-level linkages of databases from the WA Birth and Death Registry, Midwives Notification System, Hospital Morbidity Data Collection and PathWest Respiratory Virus Surveillance Dataset amongst other administrative datasets. The analysis presented in Taye et al. divides WA into three climatic regions; southern temperate, northern tropical (consisting of the Kimberley and Pilbara region), and central desert, and compared laboratory-confirmed hospitalisation rates of RSV and influenza with predicted rates to determine the under-ascertainment resulting from variable microbiological testing patterns in hospitals across WA. Using these statistical predictive models, we derived time series of laboratory-confirmed and predicted (herein referred to as derived time series for simplicity) RSV-hospitalisations of Aboriginal and non-Aboriginal children under 5 years of age, aggregated monthly, and used these time series to calibrate the transmission model.

The derived RSV-hospitalisation time series (Figure S1) indicated that RSV activity was concentrated within relatively short periods each year, although the timing of these periods varied substantially. During 2015-2019, the peak month of activity ranged from March to August, with 16-24% of annual hospitalisations occurring in the peak month, and 32-64% occurring within the three-month peak period when adjacent months were included (Table S1). This pattern is consistent with annual RSV epidemics with variable year-to-year timing rather than the more predictable seasonality typically observed in temperate settings.

### Base model

The base RSV transmission model structure used in this study is described in Giannini et al [24], with demographic and seasonal parameters adjusted to represent the Kimberley and Pilbara setting. The model is an age-structured deterministic compartmental model of the Susceptible-Exposed-Infectious-Recovered-Susceptible form. For ages under 5 years, where risk of severe RSV can decrease rapidly with maturity of the airways [25], the age groupings are one-month, then 5-years thereafter. The progression from first to repeat RSV infections are explicitly represented in the model with infectivity and risk of hospitalisation reducing after the first infection (Figure S2). The seasonal nature of RSV transmission is simulated using a cosine forcing function.

The model in Giannini et al. was stratified to represent the higher risk of severe RSV in children born preterm (defined as born <37 weeks gestation) compared with those born full-term. In temperate WA, preterm infants comprise approximately 9% of the population [26], and hence constitute an important risk group for severe RSV. As the proportion of Aboriginal children in the Kimberly and Pilbara is considerably greater than the proportion of preterm infants, the northern WA model was instead stratified by Aboriginality to capture the higher risk of RSV-hospitalisation experienced by this subpopulation. Model equations and assumptions are described in full in sections 2-7 of the Supplementary material.

### Contacts

The underlying model demographics were based on the 2016 Australian Bureau of Statistics (ABS) population estimates for the Kimberley and Pilbara regions [17–19]. A synthetic contact matrix capturing the probability of infection due to contact mixing between age groups across four settings: household, work, school and other, was constructed using the R package *conmat* [27–29], with specification to the Kimberley and Pilbara population. ABS data indicate higher average household sizes in northern WA than those represented in the United Kingdom POLYMOD study [29] which forms the baseline assumption in *conmat*. Accordingly, household contact rates were scaled to reflect these larger household sizes when adapting the contact matrix for the Kimberley and Pilbara.

### Model fitting

A Markov-chain Monte Carlo process using the Metropolis-Hastings algorithm for maximum likelihood estimation, as implemented in the R package *lazymcmc* [30], was used to fit the model to the derived RSV-hospitalisations of children aged under 5 years in the Kimberley and Pilbara. The derived monthly RSV-hospitalisations were aggregated into five age groups (0- <3 months, 3 - <6 months, 6 - <12 months, 12 - <24 months and 2 - <5 years) and stratified by Aboriginal status (see Figure S1) to enable estimation of the increased risk of hospitalisation for Aboriginal children when compared with non-Aboriginal children. There are five parameters estimated through this model fitting process: the baseline and amplitude of the seasonal forcing function, the maximum risk of hospitalisation at birth, the decay of risk by age, and the scaling of risk for Aboriginal children. These last three parameters together define the age-to-risk exponential relationship that translates infections-at-age in the model to hospitalisations-at-age (see section 6.1 of Supplementary material). To calibrate the level of infection in the model, an additional criterion included in the likelihood function was a requirement for most children to have experienced an RSV infection by the age of 2 years [31,32] (see section 6.2 of Supplementary material).

As the timing of peak RSV-hospitalisations varied between years in the derived hospitalisation series, the phase of the seasonal forcing function was not treated as a fixed parameter. Instead, for each year, the component of the likelihood associated with that year was calculated after aligning the model-simulated peak month with the peak month in the derived time series. The overall likelihood was then obtained by summing these year-specific likelihood components across all years. The model fit was done in two steps. The five parameters were estimated using the entire derived RSV-hospitalisation time series. All estimated parameters were then fixed, except for the amplitude of the forcing function, which was re-estimated separately for 2016 and 2019. These estimates provided upper and lower bounds for the amplitude, as 2016 and 2019 represent the years of highest and lowest transmission variability respectively.

### Immunisation model

The extension of the base model to simulate the administration of the maternal vaccine RSVpreF, and the infant immunisation, nirsevimab, has been described in Giannini et al [24] (Figure S3). Model simulated nirsevimab protection aligns with clinical trial data [33] and real-world effectiveness studies [34–41], characterised with an Erlang-3 distribution that yields an average of 78% protection against RSV-hospitalisation over the 150 days following immunisation (Figure S4). An exponential waning profile consistent with the efficacy estimates of RSVpreF against RSV-hospitalisation in clinical trials [42] was used to simulate the protection characteristics of the maternal vaccine in the model (Figure S5), and Figure S6 compares the modelled protection profiles of both forms of RSV immunisation.

The model structure allows immunisation of multiple target populations simultaneously, including newborn infants and young children, and can be used to evaluate single-product or hybrid immunisation programs. Although RSVpreF only protects mothers and their newborns with protection lasting approximately 6 months, nirsevimab can be administered to older children as well as infants at birth. Both RSVpreF and nirsevimab were assumed to affect only the severity of RSV infection in the infant or child, with no impact on acquisition or transmission [43] as current evidence to suggest otherwise is limited, and the potential herd effect of vaccinating mothers has been reported as minimal in other modelling studies [44–48].

### Kimberley and Pilbara RSV immunisation scenario

In northern WA, additional to year-round access to RSVpreF funded through the National Immunisation Program, nirsevimab is available at birth to those infants whose mother is immunocompromised or did not receive RSVpreF more than 2 weeks prior to delivery, and to infants with pre-specified high-risk medical conditions. Aboriginal children and children with a medical risk condition, including preterm birth, chronic lung disease and congenital heart disease [49], are eligible to receive up to 2 doses of nirsevimab while under 2 years old, with a minimum interval of 6 months between doses [50].

Using the calibrated model, we simulated the RSV program in the Kimberley and Pilbara, using 2025/2026 coverage estimates of nirsevimab and Abrysvo for the region provided by the WA Department of Health using data from the Australian Immunisation Register (AIR) current as at 21 September 2026. The data was extracted on this date and includes doses administered between 1 April 2025 and 31 March 2026. The coverage estimates associated with RSVpreF and nirsevimab are provided by Aboriginality and separated into newborn coverage of both products, and nirsevimab coverage of older infants. The newborn coverage was further grouped by date of birth corresponding to the peak and off-season RSV 6-month periods in temperate WA. For newborns born between April and September, RSVpreF coverage was estimated at 32% and 52% for Aboriginal and non-Aboriginal infants respectively, and corresponding nirsevimab coverage estimates were 37% and 19%, based on the 2025 AIR data. For newborns born from October to March, RSVpreF coverage was 39% and 52%, and nirsevimab estimates were 19% and 7%, for Aboriginal and non-Aboriginal infants. Our scenario also applied 11% nirsevimab coverage of older eligible Aboriginal infants and assumed that this dose occurred at age 6 months.

Using these coverage estimates, we modelled the RSV program in northern WA under three assumptions for the timing of peak RSV activity—March, June, and August—representing the range observed in the 2015–2019 derived time series. Each timing scenario was evaluated in combination with the three levels of transmission amplitude variability estimated during model fitting. Program impact was measured as the number of hospitalisations averted compared with a counterfactual scenario without immunisation.

## Results

### Model fit

The model reproduced the main features of the derived RSV-hospitalisation time series, capturing the variability of epidemic magnitude and the consistently higher hospitalisation rates of Aboriginal children compared to non-Aboriginal children (Figure 1). Modelled peak month hospitalisation rates for Aboriginal children under 5 years ranged from approximately 29.2-60.3 hospitalisations per 10,000 children, compared with 10.8-22.3 per 10,000 children for non-Aboriginal children. The parameter values estimated through model fitting are presented in Table S4 as point estimates derived from the MCMC posterior distributions. For the seasonal amplitude parameter, three maximum likelihood estimates are reported representing the average, minimum and maximum levels of variability.

**Figure 1:**
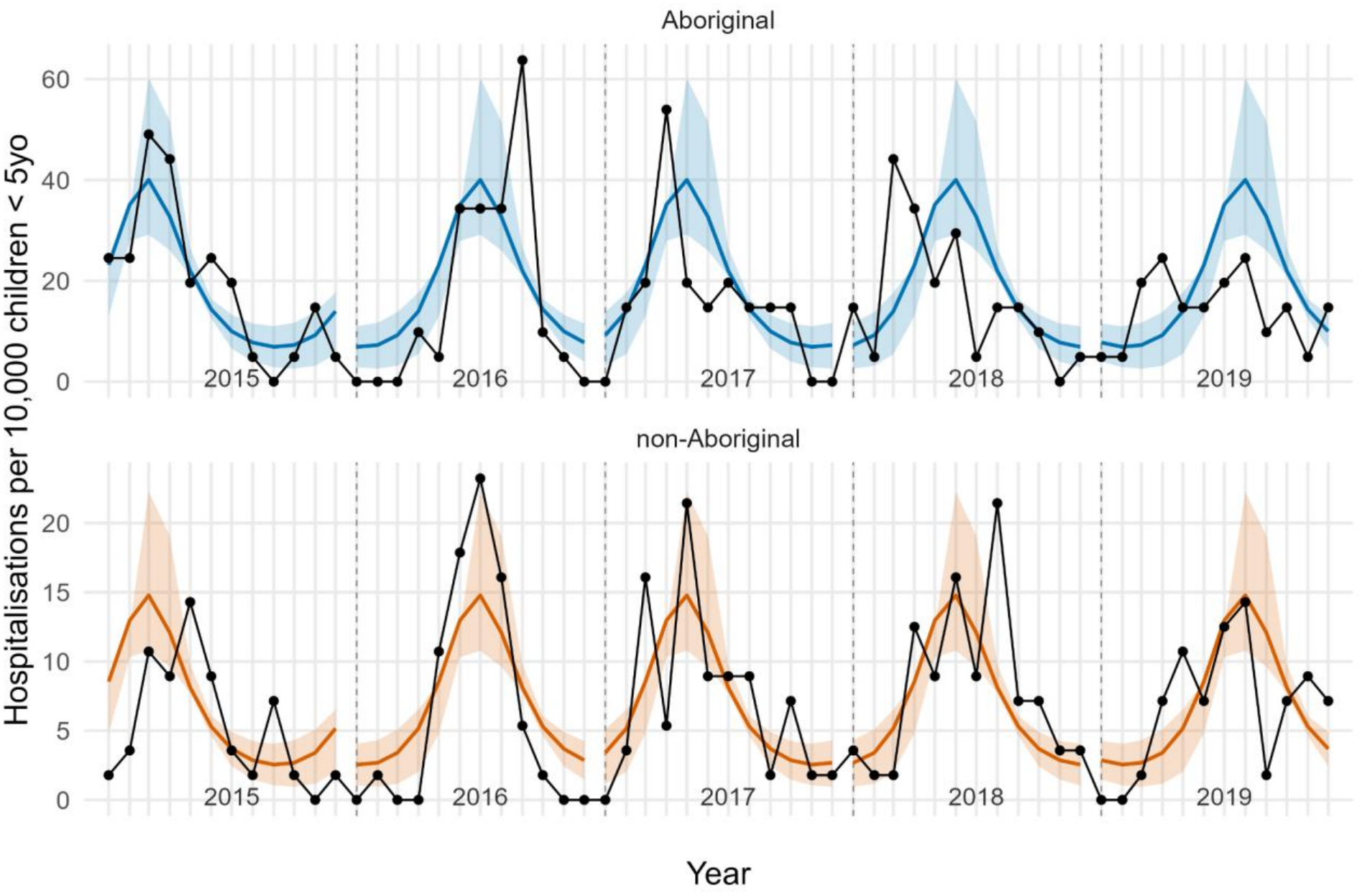
Model predicted RSV-hospitalisation rates of Aboriginal (blue) and non-Aboriginal (orange) children younger than 5 years compared to the derived time series (black). Orange and blue bold lines are model output when average seasonal amplitude variability is assumed. The lower and upper bounds of shaded areas correspond to the assumption of minimum and maximum seasonal amplitude variability.

While the estimated probability of hospitalisation at birth from a first RSV infection was similar between the Kimberley and Pilbara model to the temperate WA (Perth and surrounds) model [51], the decline in this probability with age was substantially slower in the Kimberley and Pilbara (Figure 2). Consequently, we estimated that the RSV-associated hospitalisation risk remains higher across infancy and early childhood in northern WA than in the southern temperate regions. The risk of hospitalisation for Aboriginal children, represented in the model by a scaling parameter applied to the exponential risk curve, was estimated to be 2.71 times that of non-Aboriginal children.

**Figure 2:**
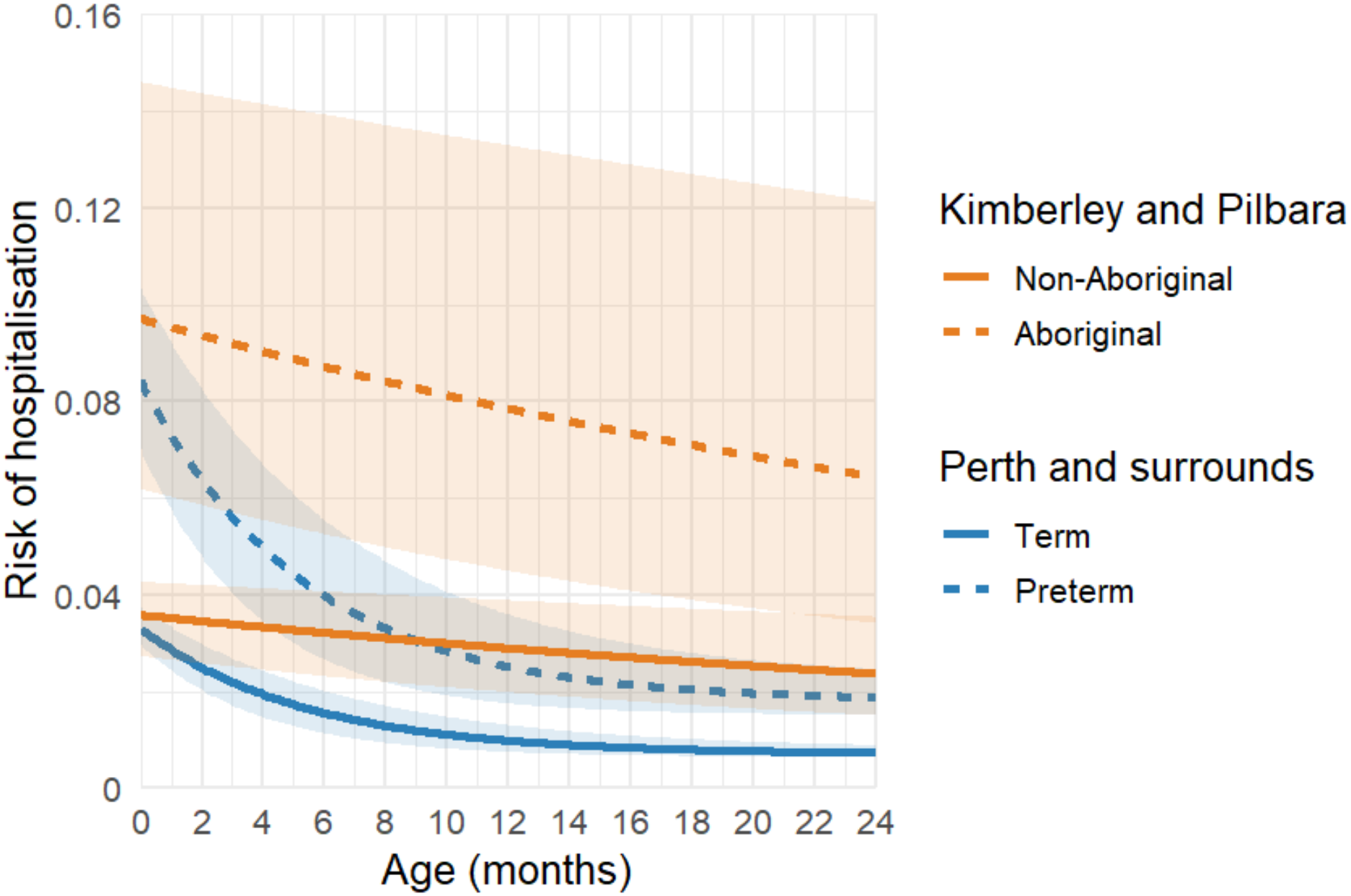
A comparison of the fitted age-to-risk exponential function relating age (in months) to the risk of RSV-hospitalisation from a first infection in the Kimberley and Pilbara model (orange) and the temperate WA model (blue). The dashed lines indicate the increased risk of severe infection experienced by high-risk groups in each model setting; for the Kimberely and Pilbara, this is Aboriginal children, and for the temperate WA model [51], this is children born preterm. The shading indicates the function when the 2.5 and 97.5 percentile estimates for the fitted parameters are assumed.

### Immunisation scenario analysis

Despite year-round availability of both modes of immunisation, the coverage estimates suggest some seasonality to nirsevimab uptake with 12-18% more doses administered to newborns born between April and September, coinciding with the winter season and the winter RSV prevention program in temperate WA. Figure 3 and Table 1 present modelled estimates of the impact of the 2025 WA RSV immunisation program in the Kimberley and Pilbara using the Australian Immunisation Register reported coverage estimates of nirsevimab and RSVpreF. A greater proportion of Aboriginal newborn infants received nirsevimab compared to non-Aboriginal newborn infants. Consequently, although combined coverage of RSVpreF and nirsevimab was slightly lower for Aboriginal infants, the reduction in RSV-hospitalisations was greater because nirsevimab is assumed to be more effective than RSVpreF (Figure S6). Only 11% of older Aboriginal infants were estimated to have received nirsevimab, producing a small impact on RSV-hospitalisations in older age groups.

**Figure 3:**
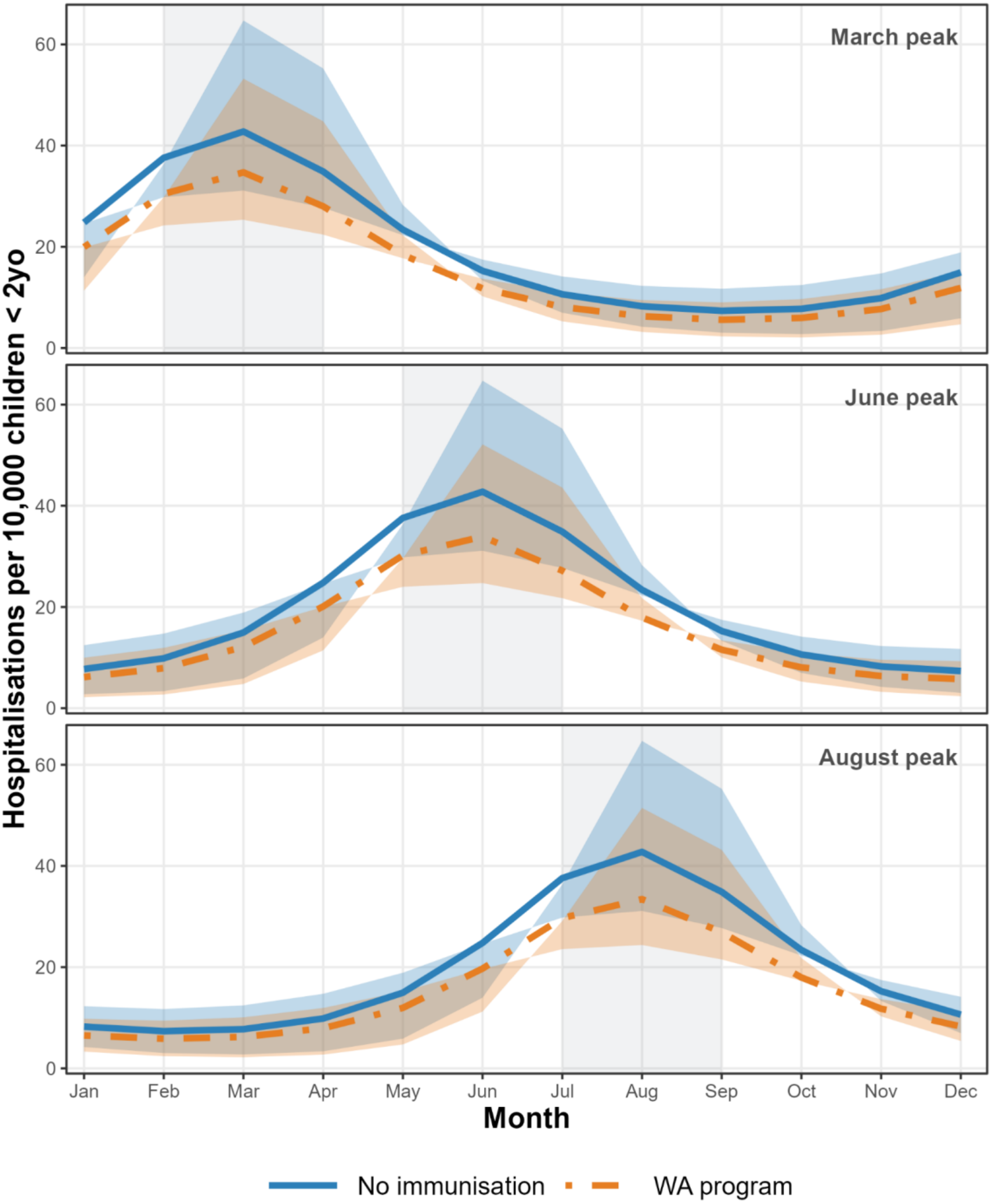
Modelled RSV-hospitalisation rates of children under 2 years assuming no immunisation (solid lines) and for the WA program under the observed 2025/2026 WA Kimberley and Pilbara coverage levels (dot-dashed lines). Scenario output is presented for three assumptions of timing of peak RSV activity: March, June and August. Black lines represent model output when average seasonal amplitude variability is assumed. The blue and orange shading correspond to the range of values for no immunisation and WA program scenarios respectively when the minimum and maximum seasonal amplitude variability are assumed.

**Table 1:** Modelled annual percentage reduction in RSV hospitalisations under observed 2025/2026 Kimberley and Pilbara immunisation coverage for the midline assumption of seasonality. Results are shown by age group for three assumed RSV peak timings (March, June and August), an overall value and by Aboriginality.

| **Annual hospitalisations averted (%)** |  |  |  |  |
| **Assumed RSV peak** | **Age** | **Overall** | **Non-Aboriginal** | **Aboriginal** |
|---|---|---|---|---|
| March | < 3 months | 45.18 | 44.35 | 46.04 |
|  | 3 to <6 months | 24.88 | 24.02 | 25.75 |
|  | 6 to <12 months | 13.20 | 10.06 | 16.38 |
|  | 0 to < 24 months | 20.50 | 19.10 | 21.92 |
| June | < 3 months | 48.15 | 47.27 | 49.05 |
|  | 3 to <6 months | 25.21 | 24.33 | 26.11 |
|  | 6 to <12 months | 12.80 | 9.63 | 16.02 |
|  | 0 to < 24 months | 21.17 | 19.74 | 22.61 |
| August | < 3 months | 48.85 | 47.91 | 49.79 |
|  | 3 to <6 months | 26.25 | 25.30 | 27.20 |
|  | 6 to <12 months | 12.88 | 9.69 | 16.12 |
|  | 0 to < 24 months | 21.57 | 20.11 | 23.05 |

As expected, the benefits of the immunisation program were concentrated among the youngest, with the greatest impact observed in infants aged under 3 months. The modelled impact of the RSV immunisation program was greatest when RSV activity peaked later in the year. Under the observed coverage patterns, a larger proportion of newborn infants are predicted to be protected if the RSV peak occurs later in the year than for an earlier March peak, resulting in greater reductions in RSV-related hospitalisations. The degree of seasonality, (represented by the low, average and high amplitude assumptions of the seasonal forcing function) influenced the proportion of RSV-hospitalisations averted during the peak 3-month period. Under the average seasonal assumption, approximately 44-49% of annual hospitalisation averted in children under 2 years occurred within this period. This proportion decreased to 35-39% under the assumption of low-seasonality, and increased to 62-65% when high-seasonality was assumed.

## Discussion

Tropical regions with variable RSV activity present a challenging setting in which to develop and evaluate immunisation programs. Unlike temperate regions, which typically experience regular annual epidemics, the timing and magnitude of RSV activity in tropical settings can be highly variable. This variability can substantially influence the impact of immunisation, and complicate assessment of the relationship between coverage, protection and disease outcomes.

We calibrated a compartmental model of RSV transmission to the tropical Kimberley and Pilbara regions of WA, and used the model to evaluate the current infant RSV immunisation program under observed coverage of nirsevimab and RSVpreF. The WA program provides year-round access to nirsevimab in these northern regions, in recognition of ongoing RSV activity throughout the year. Although northern WA experiences annual RSV epidemics, the timing and magnitude of these epidemics are considerably less predictable than in the temperate south of WA. Our modelling showed that approximately half of the annual impact of the current immunisation program occurs during epidemic peak periods, with this proportion reaching as high as 65% in some years. However, the timing of peak RSV activity varies substantially between years, meaning that an immunisation strategy optimised for one season would not necessarily provide optimal protection in subsequent years. Maintaining high newborn immunisation coverage throughout the year therefore provides more consistent protection against RSV-hospitalisation, regardless of when peak transmission occurs. Given the evidence of peak RSV activity, infants born well before a period of increased RSV transmission may experience waning protection before their first major exposure to RSV, leaving them vulnerable during their first RSV season [52]. In addition to consistent newborn protection through either RSVpreF or nirsevimab, a supplementary nirsevimab dose at 6 months of age could therefore be beneficial in these northern regions of WA.

The calibrated model was stratified to explicitly account for the increased risk of severe RSV disease among Aboriginal infants, enabling evaluation of the WA RSV immunisation program within this high-risk population. Although Aboriginal infants are eligible for a second RSV immunisation dose at least six months after their initial dose, uptake of nirsevimab among older Aboriginal infants was extremely low in the 2025/2026 season, resulting in only minimal additional benefit at the population level. If implemented with higher coverage, however, this component of the program could substantially reduce RSV burden among Aboriginal infants. Further insights into acceptability, awareness of eligibility and immunisation access are needed here to address any potential barriers. Depending on the timing of administration, a second dose could extend protection across the period of highest risk, ensuring coverage during the first RSV season regardless of when in the year the peak RSV activity occurs.

The estimated age-related risk of hospitalisation following a first RSV infection was notably different in our Kimberley and Pilbara model compared with our previously published southern temperate WA model. Although the estimated risk at birth was similar in both settings, the decline in risk with age was substantially slower in northern WA. A possible explanation is that in remote settings, geographic isolation meaning longer travel times and limited access to primary and outpatient care may influence decisions regarding hospital admission [53].

Consequently, hospitalisation may be a less direct measure of disease severity than in metropolitan settings, and the slower decline in hospitalisation risk with age may partly reflect differences in healthcare delivery and admission practices. If hospitalisation risk following infection does remain elevated for longer in northern WA, this would strengthen the case for a supplementary nirsevimab dose at 6 months of age to ensure protection is maintained during periods of high RSV activity that coincide with the first major exposure to RSV infection. These findings need to be replicated in other northern settings across Australia.

Our model has limitations. The lack of data characterising contact networks in remote settings such as the Kimberley and Pilbara means that assumed age-specific mixing and contact patterns may not reflect the setting adequately, particularly for the Aboriginal population where households are fluid, larger in size and may often extend across multiple dwellings [54–56]. A mischaracterisation of the contact structure, though, will likely be compensated by adjustment of transmission parameter estimates in model calibration [57], hence resulting in similar model fits to the hospitalisation time series despite differing underlying assumptions. While this uncertainty may affect interpretation of parameter estimates, it is unlikely to affect conclusions from scenario analysis using the resulting model.

The immunisation record data used to estimate coverage of the 2025/2026 WA RSV immunisation program do not include records for pregnant women or identifiers linking mothers and infants, and hence maternal vaccination coverage may be underestimated. The model also assumes that immunisation is administered only to eligible children who are not currently infected, do not have temporary immunity from a recent infection, and are not already protected by previous RSV immunisation. Furthermore, where both maternal vaccination and newborn nirsevimab are received, protection is assumed to be primarily determined by nirsevimab. Although these assumptions may affect estimates of absolute program impact, the primary objective of this analysis was to assess performance under different assumptions regarding the timing of peak RSV activity. As such, the relative differences observed between scenarios are unlikely to be affected by these limitations.

As RSV immunisation programs are established in Australia and globally, data-driven evidence is needed to inform decisions regarding the timing, coverage, effectiveness, and cost-effectiveness of strategies [58]. Consistent with priorities identified in the 2025 WHO position paper [59], setting-specific modelling is needed in regions with distinct RSV epidemiology, particularly to evaluate the timing of interventions relative to local RSV activity. This study helps to address the gap, being the first to model RSV immunisation strategies in a tropical Australian setting. The findings may be relevant to regions with similar climatic and demographic areas in Australia and could inform future evaluations of RSV immunisation programs implemented in other jurisdictions nationally.

## Data availability

The datasets generated and/or analysed during the current study are not publicly available due to the terms of the ethics approval granted by the Western Australian Department of Health Human Research Ethics Committee and data disclosure policies of the Data Providers.

## Code availability

The R program code for the dynamic transmission model is available on *github* at https://github.com/fionagi/rsvmod.north

## Contribution

FG, ABH, KG and HCM conceptualised and designed the study. FG developed the model code and conducted analysis with technical input from ABH and KG. HCM advised on RSV epidemiology. CCB provided effectiveness and coverage estimates and input into the modelled scenarios. BT provided the predicted time series. FG wrote the first draft. All authors contributed with critical input, reviewing and editing of the manuscript, and have approved the final version.

## Acknowledgements

The authors would like to thank the Linkage, Data Outputs and ISPD Client Services Teams at Western Australian Data Linkage Services, as well as the Western Australia Midwife Notification System, Emergency Department Data Collection, Hospital Morbidity Data Collection, Birth and Death Registrations Data Collections, WA Notifiable Infectious Diseases Database, and PathWest Laboratory Respiratory Viral Surveillance Database.

The RISE Investigator Team is Hannah C Moore, Christopher C Blyth, Peter Richmond, Kathryn Glass, Alexandra B Hogan, Jeff Cannon, Avram Levy, Paul Effler, Kristine Macartney, Catherine Hughes, Melissa Penny, Sami Carlson, Bette Liu, Rachel Foong, Meredith Borland, Cara Minney-Smith, Amber Bates, Louis Bont and Leslie-Ann Conway.

## Ethics statement

Ethical approval was granted by the WA Department of Health Human Research Ethics Committee [Project ID: RGS4675] and the Western Australian Aboriginal Health Ethics Committee [Project ID: 1138]. Due to the retrospective nature of the study, informed consent was waived by the WA Department of Health Human Research Ethics Committee.

