## Supplementary material for "Modelling RSV transmission dynamics and impact of immunisation in the tropical north of Western Australia"




| | |
| --- | --- |
| 1. Hospitalisation time series for under 5-year-old children | 2 |
| Figure S1 | 2 |
| Table S1 | 3 |
| 2. Parameter values | 4 |
| Table S2 | 4 |
| Table S3 | 5 |
| 3. Model structure | 6 |
| Figure S2 | 6 |
| 4. Model equations | 7 |
| 5. Contact matrix | 11 |
| Figure S3 | 11 |
| 6. Model fitting | 12 |
| 6.1. Age-to-risk function | 12 |
| 6.2. Log likelihood | 12 |
| 6.3. Parameter estimates | 13 |
| Table S4 | 14 |
| 7. Immunisation protection profiles | 15 |
| 7.1. Monoclonal antibody | 15 |
| Figure S4 | 15 |
| 7.2. Maternal vaccine | 16 |
| Figure S5 | 16 |
| Figure S6 | 17 |
| References | 18 |

### 1. Hospitalisation time series for under 5-year-old children

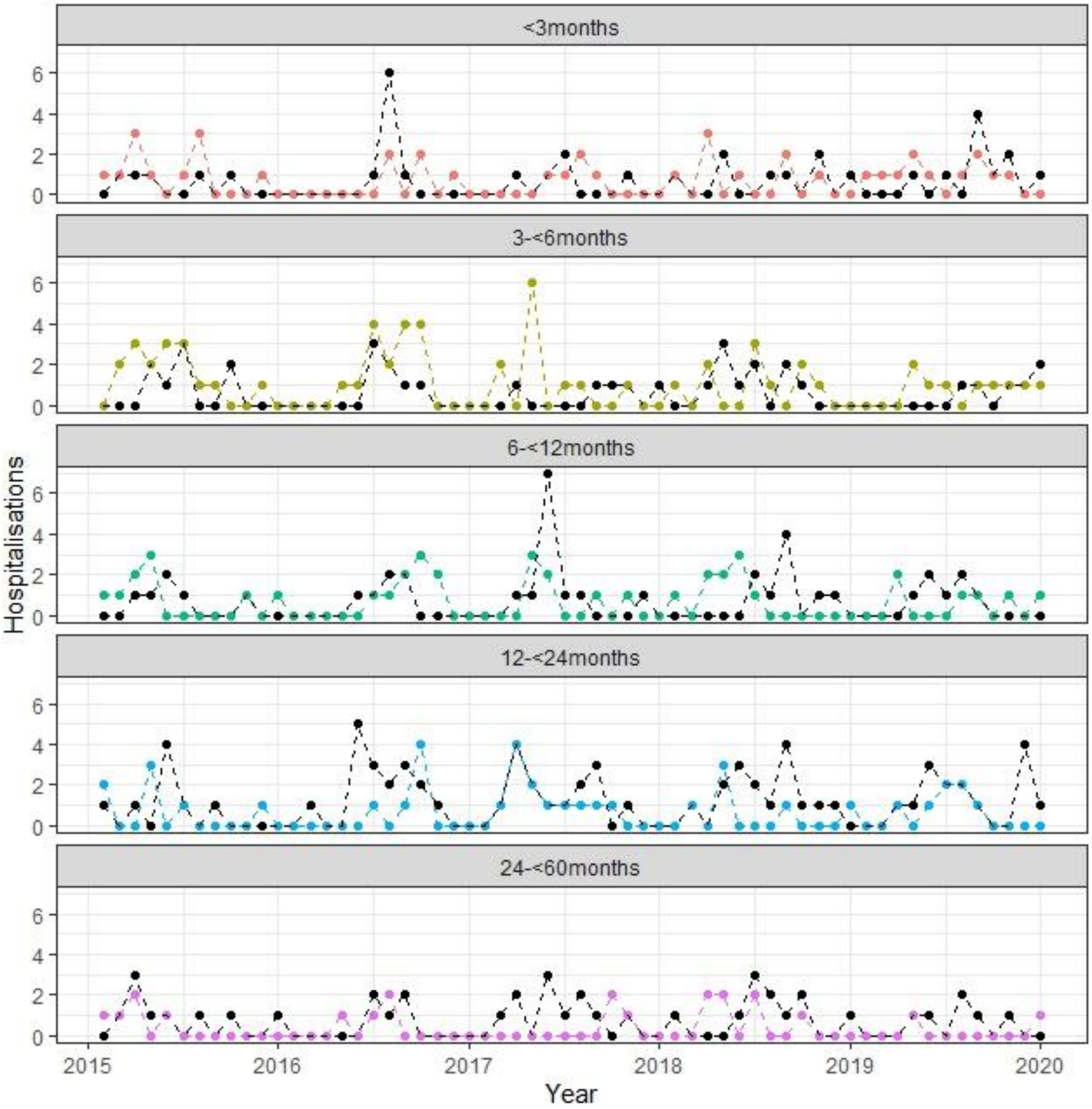


**Figure S1:** Predicted time series of monthly RSV-hospitalisations in northern WA of infants/children under 3-months, 3-to-6-months, 6-to-12-months, 12-to-24-months and 24-to-60-months, for Aboriginal children (coloured dots) and non-Aboriginal children (black dots).

**Table S1**: Timing and concentration of annual RSV-hospitalisations in northern WA of children aged <5 years, based on the predicted monthly hospitalisations from 2015-2019. The table shows the month of peak RSV activity each year, the percentage of annual RSV-hospitalisations occurring in the peak month, and the percentage occurring within the 3-month period centred on the peak month.

| Year | Peak Month | Peak month % of annual total | Peak 3-month % of annual total |
| --- | --- | --- | --- |
| 2015 | March | 19.05 | 44.05 |
| 2016 | July | 24.10 | 63.86 |
| 2017 | May | 18.60 | 44.19 |
| 2018 | June | 15.96 | 31.91 |
| 2019 | August | 16.46 | 34.18 |

#### 2. Parameter values

**Table S2**: Parameter values for base and risk models.

| Parameter | Definition | Fixed/Fitted | Value(s) | Reference |
| --- | --- | --- | --- | --- |
| $1/\gamma_0$ | Infectious period (days) for first exposure | Fixed | 10 | [1,2] |
| $1/\gamma_1$ | Infectious period (days) for second (and subsequent) exposures | Fixed | 7 | [1,2] |
| $\tilde{\omega}$ | Reduced infectiousness of those who have experienced at least one prior infection | Fixed | 0.7 | [1,3,4] |
| $1/\delta$ | Latent period (days) | Fixed | 4 | [5] |
| $1/\nu_I$ | Immunity period due to infection (days) | Fixed | 230 | [6] |
| $1/\eta$ | Durability of natural maternal immunity (days) | Fixed | 142.5 | [7] |
| $\sigma_i$ | Reduced susceptibility due to natural maternal immunity at age, i where i is in months for infants less than 1 year old | Fixed | See Table S3 | [7] |
| $\sigma_E$ | Reduced susceptibility due to previous exposure | Fixed | 0.77 | [5,8–11] |
| $b_0$ | Transmission coefficient | Fitted | 0.0385 | Fitted value |
| $b_1$ | Amplitude of seasonal forcing | Fitted | 0.0766 (0.0432, 0.1349) | Fitted value (full series, low and high years) |
| A | Average maximum risk of hospitalisation of term infants (at age 0) | Fitted | 0.0288 | Fitted value |
| B | Decay constant | Fitted | 0.0227 | Fitted value |
| C | Average minimum risk of hospitalisation across all ages | Fitted | 0.0071 | [12] |
| D | Scaling factor lowering risk for those with prior exposures | Fixed | 0.2 | [13,14] |
| N | Combined population of Kimberley and Pilbara aged 0-79 | Fixed | 93,664 | ABS population 2016 [15] |

| | | | | |
| --- | --- | --- | --- | --- |
| $\boldsymbol{\alpha}$ | Proportion of population Aboriginal | Fixed | 0.267 | ABS population 2016 [16,17] |
| E | Scaling factor increasing risk for Aboriginal infants/children | Fitted | 2.7075 | Fitted value |
| $1/\nu_M$ | mAb average durability (days) | Fixed | 150 | [18–20] |
| $1/\nu_v$ | Maternal vaccine average durability (days) | Fitted | 120 | Figure S6 |

**Table S3**: Reduced susceptibility due to natural maternal immunity ($\sigma_i$) for the first year of life, assuming 37% of mothers pass on RSV antibodies at birth [12] and protection decays exponentially with a mean of $1/\lambda = 142.5$ days as in [7]. These are monthly midpoints.

| **Age** (months) | $\boldsymbol{\sigma_i}$ |
| --- | --- |
| 0-<1 | 0.6674784 |
| 1-<2 | 0.7314309 |
| 2-<3 | 0.7830837 |
| 3-<4 | 0.8248023 |
| 4-<5 | 0.8584973 |
| 5-<6 | 0.8857119 |
| 6-<7 | 0.9076925 |
| 7-<8 | 0.9254456 |
| 8-<9 | 0.9397843 |
| 9-<10 | 0.9513653 |
| 10-<11 | 0.9607190 |
| 11-<12 | 0.9682738 |

### 3. Model structure

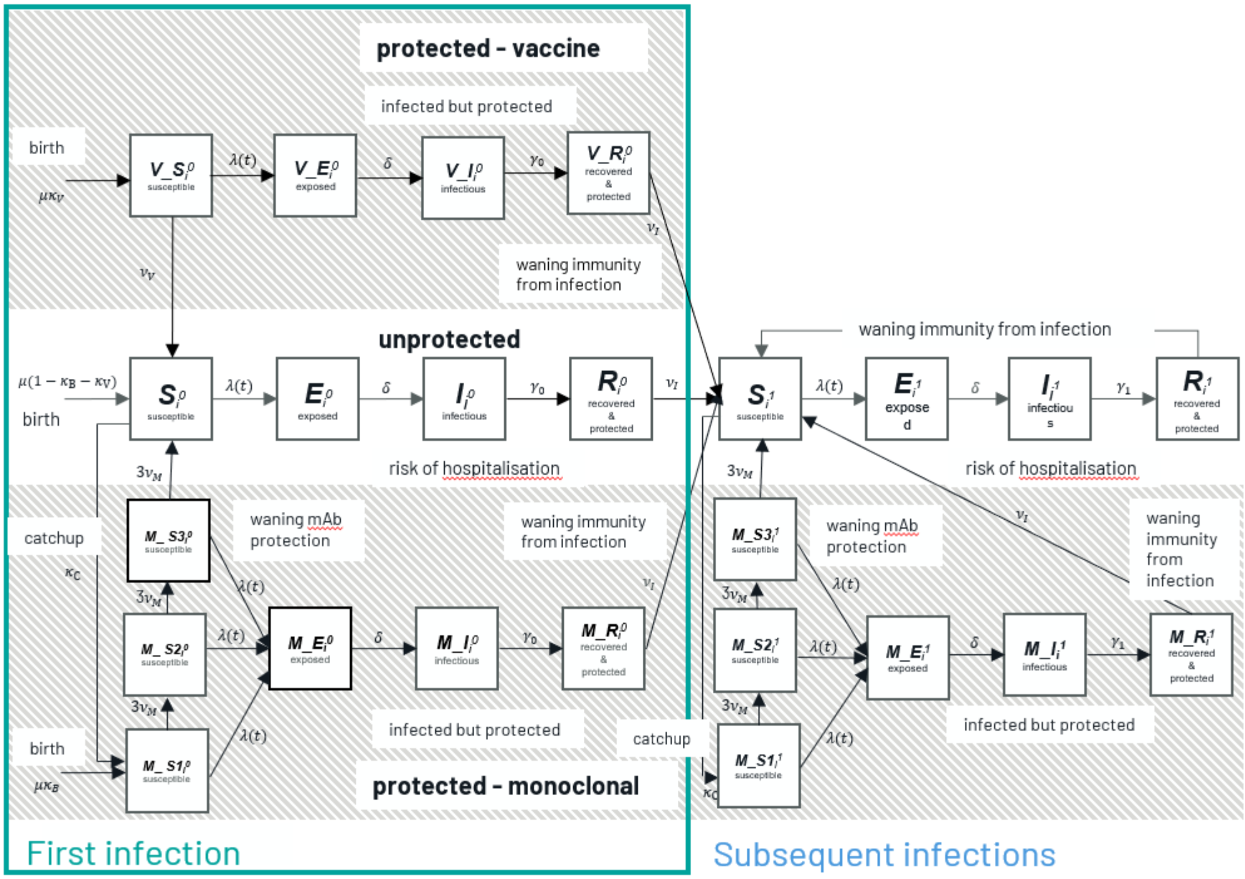


**Figure S2:** Schematic representation of the RSV transmission model including maternal vaccine, Abrysvo and monoclonal antibody, nirsevimab immunisation (at birth and older) for each age class i, where each state (susceptible, exposed, infectious, and recovered) for both naive (superscript 0) and repeat (superscript 1) exposures, represents a proportion of the total population. $\lambda(t)$ represents the force of infection, which is driven by the proportion of the population that is infectious and incorporates seasonally-fluctuating transmission, $1/\delta$ is the latency period, $1/\gamma_0$ and $1/\gamma_1$ are the infectious periods for first and subsequent infections, $1/\nu_I$ is the immunity period after infection and $1/\nu_M$ the immunity period after mAb immunisation. The birth rate is denoted by $\mu$, and $K_B$ and $K_C$ are the mAb coverage rates for newborns and older infants respectively, and $K_V$ is the maternal vaccine coverage rate.

### 4. Model equations

The equations below describe the base and immunisation models respectively, where the base model does not include immunisation, and the immunisation model includes the use of mAb at different ages and the protection of the maternal vaccine at birth. $S_i$ represents the number of susceptible individuals in age group $i$, $E_i$ represents the number of exposed individuals (infected but not yet infectious), $I_i$ represents the number of infectious individuals, and $R_i$ represents the number of recovered and temporarily immune individuals. The superscript 0 and 1 indicate naive and subsequent exposures respectively. The indices $i$ and $j$ represent the 75 age cohorts where $1 \leq i \leq 60$ are the monthly age groups from 0 to 59 months of age, and then $60 < i \leq 75$ are 5-year age groups starting at 5-9 years.

The transmission function $\lambda_i$ is the force of infection on age group $i$ at time $t$. The transmission function phase shift parameter, ø, was fixed by the assumption that peak infections occurred in June with sensitivity analysis assuming peak months of March and August, and the contact matrix $M_{i,j}$, represents the number of contacts that an individual in age group $j$ has with individuals in age group $i$. When $i = 1$, $\mu$ is the birth rate and $0$ otherwise. The ageing rate of individuals in age group $i$ is represented by $\tau_i$ with $\tau_{i-1} = 0$ if $i = 1$ and $\tau_{75} = \mu$ as mortality only occurs in the oldest age group, and is equal to the birth rate in the closed system. The scaling of susceptibility dependent on age (including susceptibility reduction due to natural immunity in the first three months) is represented by $\sigma_i$ and $\bar{\sigma}_i$ is the combination of scaling susceptibility due to age and prior exposure. All other parameters are defined in Table S1.

For the immunisation model, variables prefixed by “$M\_$” indicate individuals are protected by mAb and “$V\_$” indicate individuals are protected by the maternal vaccine. When protected and infected, i.e. in compartments $M\_I_i^0$, $M\_I_i^1$ or $V\_I_I^0$, there is no risk of hospitalisation. If $1/\nu_M$ is the durability of the mAb, then $1/\nu_{\bar{M}} = 1/3\nu_M$ so that on average, an individual is in each of the three mAb protected susceptible compartments for a third of the total duration of protection of the mAb.

In all simulations, the model is “run-in” for a period of 12 years, and then output is checked to ensure solutions have reached equilibrium.

#### *Base model*

The base model can be represented by the following equations, noting the equations using variables denoted with a bar correspond to the Aboriginal risk group and without the bar, the non-Aboriginal population,

$$\frac{dS_i^0}{dt} = (1-\alpha)\mu + \tau_{i-1}S_{i-1}^0 - (\lambda_i\sigma_i + \tau_i)S_i^0$$ (Non-Aboriginal population)

$$\frac{dE_i^0}{dt} = \tau_{i-1}E_{i-1}^0 + \lambda_i\sigma_i S_i^0 - (\delta + \tau_i)E_i^0$$

$$\frac{dI_i^0}{dt} = \tau_{i-1}I_{i-1}^0 + \delta E_i^0 - (\gamma_0 + \tau_i)I_i^0$$

$$\frac{dR_i^0}{dt} = \tau_{i-1}R_{i-1}^0 + \gamma_0 I_i^0 - (\nu + \tau_i)R_i^0$$

$$\frac{dS_i^1}{dt} = \tau_{i-1}S_{i-1}^1 - (\lambda_i\bar{\sigma}_i + \tau_i)S_i^1 + \nu(R_i^1 + R_i^0)$$

$$\frac{dE_i^1}{dt} = \tau_{i-1}E_{i-1}^1 + \lambda_i\bar{\sigma}_i S_i^1 - (\delta + \tau_i)E_i^1$$

$$\frac{dI_i^1}{dt} = \tau_{i-1}I_{i-1}^1 + \delta E_i^1 - (\gamma_1 + \tau_i)I_i^1$$

$$\frac{dR_i^1}{dt} = \tau_{i-1}R_{i-1}^1 + \gamma_1 I_i^1 - (\nu + \tau_i)R_i^1$$

$$\frac{d\bar{S}_i^0}{dt} = \alpha\mu + \bar{\tau}_{i-1}\bar{S}_{i-1}^0 - (\lambda_i\sigma_i + \bar{\tau}_i)\bar{S}_i^0$$ (Aboriginal population)

$$\frac{d\bar{E}_i^0}{dt} = \bar{\tau}_{i-1}\bar{E}_{i-1}^0 + \lambda_i\sigma_i\bar{S}_i^0 - (\delta + \bar{\tau}_i)\bar{E}_i^0$$

$$\frac{d\bar{I}_i^0}{dt} = \bar{\tau}_{i-1}\bar{I}_{i-1} + \delta\bar{E}_i^0 - (\gamma_0 + \bar{\tau}_i)\bar{I}_i^0$$

$$\frac{d\bar{R}_i^0}{dt} = \bar{\tau}_{i-1}\bar{R}_{i-1}^0 + \gamma_0\bar{I}_i^0 - (\nu + \bar{\tau}_i)\bar{R}_i^0$$

$$\frac{d\bar{S}_i^1}{dt} = \bar{\tau}_{i-1}\bar{S}_{i-1}^1 - (\lambda_i\bar{\sigma}_i + \bar{\tau}_i)\bar{S}_i^1 + \nu(\bar{R}_i^1 + \bar{R}_i^0)$$

$$\frac{d\bar{E}_i^1}{dt} = \bar{\tau}_{i-1}\bar{E}_{i-1}^1 + \lambda_i\bar{\sigma}_i\bar{S}_i^1 - (\delta + \bar{\tau}_i)\bar{E}_i^1$$

$$\frac{d\bar{I}_i^1}{dt} = \bar{\tau}_{i-1}\bar{I}_{i-1}^1 + \delta\bar{E}_i^1 - (\gamma_1 + \bar{\tau}_i)\bar{I}_i^1$$

$$\frac{d\bar{R}_i^1}{dt} = \bar{\tau}_{i-1}\bar{R}_{i-1}^1 + \gamma_1\bar{I}_i^1 - (\nu + \bar{\tau}_i)\bar{R}_i^1$$

The transmission function is represented by the following,

$$\lambda_i = b_0(1 + b_1\cos(\frac{2\pi t}{12} + \phi))\sum_{j=1}^{j_{max}} M_{i,j}\frac{(I_j^0 + \tilde{\omega}I_j^1 + \bar{I}_j^0 + \tilde{\omega}\bar{I}_j^1)}{N_j}$$

*Immunisation model*

We show here the equations for the immunisation model, combining the Aboriginal and non-Aboriginal populations for clarity. These equations are extended in the same way as shown in the base model equations to stratify the Aboriginal and non-Aboriginal populations.

(unprotected)

$$\frac{dS_i^0}{dt} = \mu(1 - \kappa_B - \kappa_V) + (\tau_{i-1} - \kappa_C)S_{i-1}^0 - (\lambda_i\sigma_i + \tau_i)S_i^0 + \nu_{\bar{M}}M\_S3_i^0 + \nu_V V\_S_i^0$$

$$\frac{dE_i^0}{dt} = \tau_{i-1}E_{i-1}^0 + \lambda_i\sigma_i S_i^0 - (\delta + \tau_i)E_i^0$$

$$\frac{dI_i^0}{dt} = \tau_{i-1}I_{i-1}^0 + \delta E_i^0 - (\gamma_0 + \tau_i)I_i^0$$

$$\frac{dR_i^0}{dt} = \tau_{i-1}R_{i-1}^0 + \gamma_0 I_i^0 - (\nu + \tau_i)R_i^0$$

$$\frac{dS_i^1}{dt} = (\tau_{i-1} - \kappa_C)S_{i-1}^1 - (\lambda_i\bar{\sigma}_i + \tau_i)S_i^1 + \nu(R_i^0 + R_i^1 + M\_R_i^0 + M\_R_i^1) + \nu_{\bar{M}}M\_S3_i^1$$

$$\frac{dE_i^1}{dt} = \tau_{i-1}E_{i-1}^1 + \lambda_i\bar{\sigma}_i S_i^1 - (\delta + \tau_i)E_i^1$$

$$\frac{dI_i^1}{dt} = \tau_{i-1}I_{i-1}^1 + \delta E_i^1 - (\gamma_1 + \tau_i)I_i^1$$

$$\frac{dR_i^1}{dt} = \tau_{i-1}R_{i-1}^1 + \gamma_1 I_i^1 - (\nu + \tau_i)R_i^1$$

(protected maternal vaccine)

$$\frac{dV\_S_i^0}{dt} = \mu\kappa_V + \tau_{i-1}V\_S_{i-1}^0 - (\lambda_i\sigma_i + \tau_i)V\_S_i^0 - \nu_V V\_S_i^0$$

$$\frac{dV\_E_i^0}{dt} = \tau_{i-1}V\_E_{i-1}^0 + \lambda_i\sigma_i V\_S_i^0 - (\delta + \tau_i)V\_E_i^0$$

$$\frac{dV\_I_i^0}{dt} = \tau_{i-1}V\_I_{i-1}^0 + \delta V\_E_i^0 - (\gamma_0 + \tau_i)V\_I_i^0$$

$$\frac{dV\_R_i^0}{dt} = \tau_{i-1}V\_R_{i-1}^0 + \gamma_0 V\_I_i^0 - (\nu + \tau_i)V\_R_i^0$$

(protected mAb)

$$\frac{dM\_S1_i^0}{dt} = \mu\kappa_B + \kappa_C S_{i-1}^0 + \tau_{i-1}M\_S1_{i-1}^0 - (\lambda_i\sigma_i + \tau_i)M\_S1_i^0 - \nu_{\bar{M}}M\_S1_i^0$$

$$\frac{dM\_S2_i^0}{dt} = \nu_{\bar{M}}M\_S1_i^0 + \tau_{i-1}M_S2_{i-1}^0 - (\lambda_i\sigma_i + \tau_i)M\_S2_i^0 - \nu_{\bar{M}}M\_S2_i^0$$

$$\frac{dM\_S3_i^0}{dt} = \nu_{\bar{M}} M\_S2_i^0 + \tau_{i-1} M_S3_{i-1}^0 - (\lambda_i \sigma_i + \tau_i) M\_S3_i^0 - \nu_{\bar{M}} M\_S3_i^0$$

$$\frac{dM\_E_i^0}{dt} = \tau_{i-1} M\_E_{i-1}^0 + \lambda_i \sigma_i (M\_S1_i^0 + M\_S2_i^0 + M\_S3_i^0) - (\delta + \tau_i) M\_E_i^0$$

$$\frac{dM\_I_i^0}{dt} = \tau_{i-1} M\_I_{i-1}^0 + \delta M\_E_i^0 - (\gamma_0 + \tau_i) M\_I_i^0$$

$$\frac{dM\_R_i^0}{dt} = \tau_{i-1} M\_R_{i-1}^0 + \gamma_0 M\_I_i^0 - (\nu + \tau_i) M\_R_i^0$$

$$\frac{dM\_S1_i^1}{dt} = \kappa_C S_{i-1}^1 + \tau_{i-1} M\_S1_{i-1}^1 - (\lambda_i \bar{\sigma}_i + \tau_i) M\_S1_i^1 - \nu_{\bar{M}} M\_S1_i^1$$

$$\frac{dM\_S2_i^1}{dt} = \nu_{\bar{M}} M\_S1_i^1 + \tau_{i-1} M\_S2_{i-1}^1 - (\lambda_i \bar{\sigma}_i + \tau_i) M\_S2_i^1 - \nu_{\bar{M}} M\_S2_i^1$$

$$\frac{dM\_S3_i^1}{dt} = \nu_{\bar{M}} M\_S2_i^1 + \tau_{i-1} M\_S3_{i-1}^1 - (\lambda_i \bar{\sigma}_i + \tau_i) M\_S3_i^1 - \nu_{\bar{M}} M\_S3_i^1$$

$$\frac{dM\_E_i^1}{dt} = \tau_{i-1} M\_E_{i-1}^1 + \lambda_i \bar{\sigma}_i (M\_S1_i^1 + M\_S2_i^1 + M\_S3_i^1) - (\delta + \tau_i) M\_E_i^1$$

$$\frac{dM\_I_i^1}{dt} = \tau_{i-1} M\_I_{i-1}^1 + \delta M\_E_i^1 - (\gamma_1 + \tau_i) M\_I_i^1$$

$$\frac{dM\_R_i^1}{dt} = \tau_{i-1} M\_R_{i-1}^1 + \gamma_1 M\_I_i^1 - (\nu + \tau_i) M\_R_i^1$$

The transmission function is represented by the following,

$$\lambda_i = b_0 (1 + b_1 \cos(\frac{2\pi t}{12} + \phi)) \sum_{j=1}^{j_{max}} M_{i,j} \frac{I_j^0 + \tilde{\omega} I_j^1 + M\_I_j^0 + \tilde{\omega} M\_I_j^1 + V\_I_j^0}{N_j}$$

### 5. Contact matrix

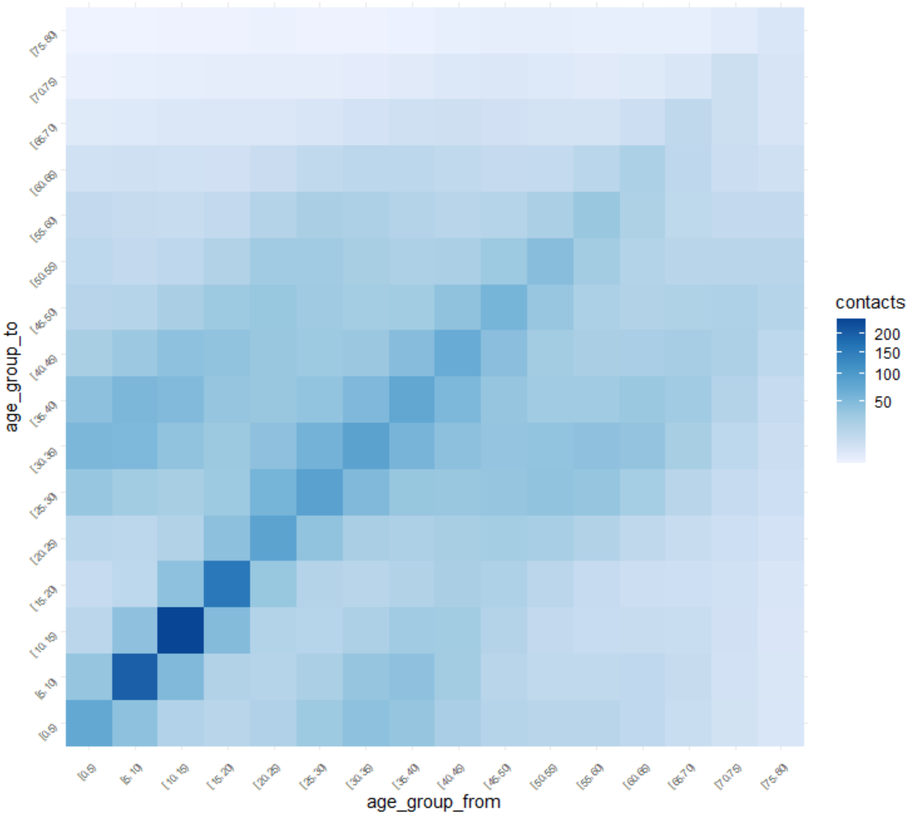


**Figure S3**: Monthly number of contacts between five-year age groups. This contact matrix was generated using the R package *conmat* based on the POLYMOD study results for the UK, normalised to 2016 Kimberley + Pilbara Western Australia population demographics. The average household size was increased to 2.88 to be consistent with ABS 2016 data for the region.

### 6. Model fitting

We used a Markov-chain Monte Carlo (MCMC) process with the Metropolis-Hastings algorithm for maximum likelihood estimation as implemented in the R package *lazymcmc* to fit the model to monthly RSV-hospitalisations from five age groups (0- 2 months, 3 - 5 months, 6 - 11 months, 12 - 23 months and 2 - <5 years), stratified by Aboriginal and non-Aboriginal populations (see Figure S1) to fit the scaling of increased risk of hospitalisation due to RSV infection for Aboriginal infants as compared to non-Aboriginal. To calibrate the level of infection in the model, the fitting also captured the criteria that most children have experienced an RSV infection by the age of two years, as described below [7,21].

#### 6.1. Age-to-risk function

We translated modelled infections to hospitalisations using a function relating age at acquisition of infection to the risk of hospitalisation. The function scales baseline risk in individuals with no prior infection to the (lower) risk in individuals with at least one prior infection, and Aboriginal (higher) risk to non-Aboriginal risk. We assumed the age-to-risk function takes an exponential decay form such that

$$y = (Ae^{-Bt} + C)DE,$$

where $y$ is the modelled probabilistic risk of hospitalisation at age $t$ (in months) given an individual is infected with RSV, with $A$ the average maximum risk increase over the minimum C for a non-Aboriginal infant (at age 0), B the exponential function decay constant, D a scaling factor (<1) modifying risk for the prior infection group reflecting a lower risk of hospitalisation, and E a scaling factor (>1) modifying risk for the Aboriginal population reflecting a higher risk of hospitalisation. We estimate A, B and E through model fitting.

#### 6.2. Log likelihood

We fit the parameters $b_0$, $b_1$, A, B and E to the RSV-hospitalisation time series (Figure S1) using MCMC for maximum likelihood estimation. To derive the log likelihood, we assumed that the number of hospitalisations each month followed a Poisson distribution. For the model with the Aboriginal/non-Aboriginal stratification, the log likelihood, $F$ is the sum of the log likelihood of the Aboriginal, $F_A$, and non-Aboriginal, $F_N$, components of the model,

$$F = F_A + F_N$$

with

$$F_A = \sum_{k=1}^{6} \sum_{m=1}^{n} (data_{k,m} \times \log(model_{k,m}) - model_{k,m})$$

and

$$F_N = \sum_{k=1}^{6} \sum_{m=1}^{n} (\overline{data}_{k,m} \times \log(\overline{model}_{k,m}) - \overline{model}_{k,m})$$

where $data_{k,m}$ and $\overline{data}_{k,m}$ are the numbers of Aboriginal and non-Aboriginal RSV hospitalisations respectively of children in age-group $k$ and month $m$, and $model_{k,m}$ and $\overline{model}_{k,m}$ are the model predicted Aboriginal and non-Aboriginal RSV hospitalisation of children in age-group $k$ and month $m$ for $k = 1, \ldots, 5$. The subscript $k$ for $k = 1, \ldots, 5$ denotes the five age-groups: 0-2 months, 3-5 months, 6-11 months, 12-23 months and 2-<5 years. For $k = 6$, $model_{6,m}$ refers to the number of individuals of age 24-<25 months in month $m$ that are in the naive susceptible compartment, i.e. the numbers of 2-year-olds that have never been infected, and $data_{6,m}$ is 5% of the total number of individuals in this age group. Similar applies for the non-Aboriginal equivalent variables.

##### 6.3. Parameter estimates

The posterior samples of model parameters were generated from 8 independent chains of the Metropolis-Hastings sampler, each run for 5000 iterations after an initial, discarded ‘warm-up’ period of 1000 iterations per chain during which the sampler step size was also tuned. Convergence was assessed by visual assessment and diagnostic metrics, ensuring that the potential scale reduction factor for all parameters had values less than 1.1, and that there were at least 1000 effective samples across the 8 chains for each parameter (see Table S4).

**Table S4:** Estimated maximum likelihood values for $b_0$ the transmission coefficient, $b_1$ the amplitude of the forcing function, and the age-to-risk function parameters: A, B and E. The Effective Sample Size (ESS) is the number of effectively independent draws from the posterior distribution that the Markov chain is equivalent to. The mean and 2.5, 25, 50, 75, and 97.5 percentile estimates are also provided.

| Parameter | ESS | Maximum likelihood estimate |
| --- | --- | --- |
| $b_0$ | 1191.685 | 0.038485 |
| $b_1$ | 1448.614 | 0.076641 |
| $b_1$ (2016) | 1164.712 | 0.134895 |
| $b_1$ (2019) | 1159.424 | 0.043246 |
| A | 1310.805 | 0.028814 |
| B | 1479.288 | 0.022708 |
| E | 1496.816 | 2.707507 |

| | Mean | 2.5% | 25% | 50% | 75% | 97.5% |
| --- | --- | --- | --- | --- | --- | --- |
| $b_0$ | 0.039486 | 0.037644 | 0.038396 | 0.038975 | 0.040804 | 0.042024 |
| $b_1$ | 0.078780 | 0.064031 | 0.073063 | 0.078302 | 0.084013 | 0.096136 |
| $b_1$ (2016) | 0.134852 | 0.111992 | 0.126118 | 0.134349 | 0.141786 | 0.155814 |
| $b_1$ (2019) | 0.044183 | 0.016761 | 0.034365 | 0.043832 | 0.052316 | 0.068028 |
| A | 0.027310 | 0.020932 | 0.024873 | 0.027129 | 0.029607 | 0.034570 |
| B | 0.022588 | 0.009744 | 0.017731 | 0.022253 | 0.027082 | 0.036948 |
| E | 2.799535 | 2.267903 | 2.598139 | 2.785770 | 2.984055 | 3.424043 |

### 7. Immunisation protection profiles

#### 7.1. Monoclonal antibody

To simulate the protection profile of mAb (nirsevimab) in the model, we assume an Erlang-3 distribution, implemented by “chaining” three exponentially- distributed protected compartments [22] (see Figure 1). Those waning from the first protected compartment move into a second and then third protected compartment, if they are not infected, before returning to an unprotected susceptible population. Chaining three monoclonal protected compartments means that, on average, the duration of protection of those receiving nirsevimab more closely follows the Erlang-3 distribution with the same mean protection period of 150 days, but with a more sustained level of protection in the earlier period and more marked drop-off of protection after 150 days as compared to the exponential distribution with the same mean (see Figure S8). An average of 78% are protected over the 150 days immediately following immunisation, compared to 63% for the exponential distribution corresponding to one protected compartment, and the proportion of those still protected drops to ~5% at 300 days rather than ~14% (Figure S8). This average of 78% protected over the first 150 days aligns well with the assumed efficacy [20], and hence we assume that if those in a nirsevimab-protected susceptible compartment are infected, there is no risk of hospitalisation. Those in protected compartments that are infected, follow the infection path in the model with the assumption that temporary protection to further infection then comes from immunity due to infection rather than from nirsevimab (Figure 1).

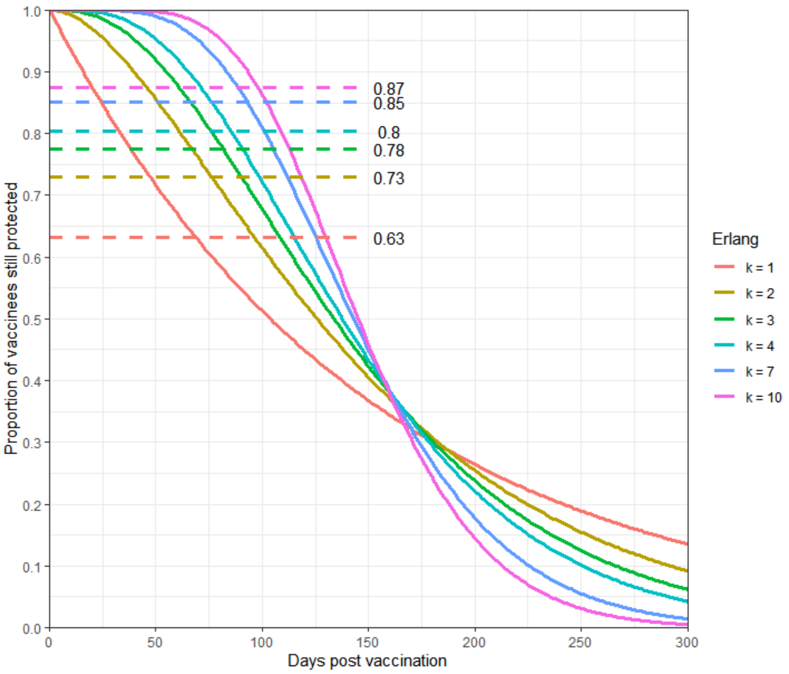


**Figure S4**: Increasing the number of mAb protected compartments from $k = 1$ to maximum of $k = 10$ and finding the resulting Erlang distribution, assuming a mean durability of 150 days post immunisation. Dashed lines give the average proportion of vaccinees protected over the first 150 days for each of the distributions.

#### 7.2. Maternal vaccine

To simulate the protection of the maternal vaccine (Abrysvo) in the model, we explored the number of compartments and average durability assumptions that best matched clinical trial efficacy estimates [23] associated with RSV-hospitalisations. The efficacy estimates associated with RSV-hospitalisations 90, 120, 180 and 360 days after birth are 68%, 60%, 57% and 33% respectively, and are indicated by the black dashed line in Figure S9. An exponential decay profile, which corresponds to one protection compartment in the model for the maternal vaccine (Figure 1), most closely matched the decay profile of the efficacy estimates. We then explored three exponential distributions with average durability of 100, 120 and 150 days (red, green and blue curves in Figure S9). The green point estimate and the associated lower and upper values of the interval bar correspond to the average proportion of vaccinees protected over the first 90, 120, 180 and 360 days for each of these distributions. The exponential waning profile with average durability of 120 days (associated with the green point estimates), most closely matched the efficacy estimates and hence was used in the model.

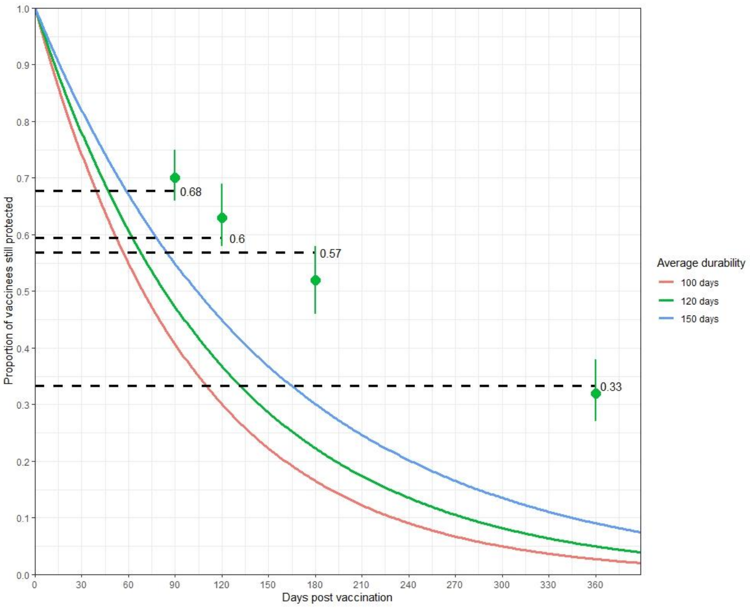


**Figure S5**: Plot illustrating the process of “fitting” a waning protection profile to the clinical trial estimates of the efficacy over 90, 120, 180 and 360 days associated with RSV-hospitalisation of maternal vaccine [23]. These estimates are provided in black alongside the dashed lines. The red, green and blue curves relate to exponential distributions assuming a mean durability of 100, 120 and 150 days post birth. The green dots are the average proportion of vaccinees protected over 90, 120, 180 and 360 days for the exponential distribution with mean 120 days, the lower limit of the bars correspond to the same values for the exponential distribution with mean of 100 days, and the upper limit corresponds to the values associated with the exponential distribution with mean of 150 days.

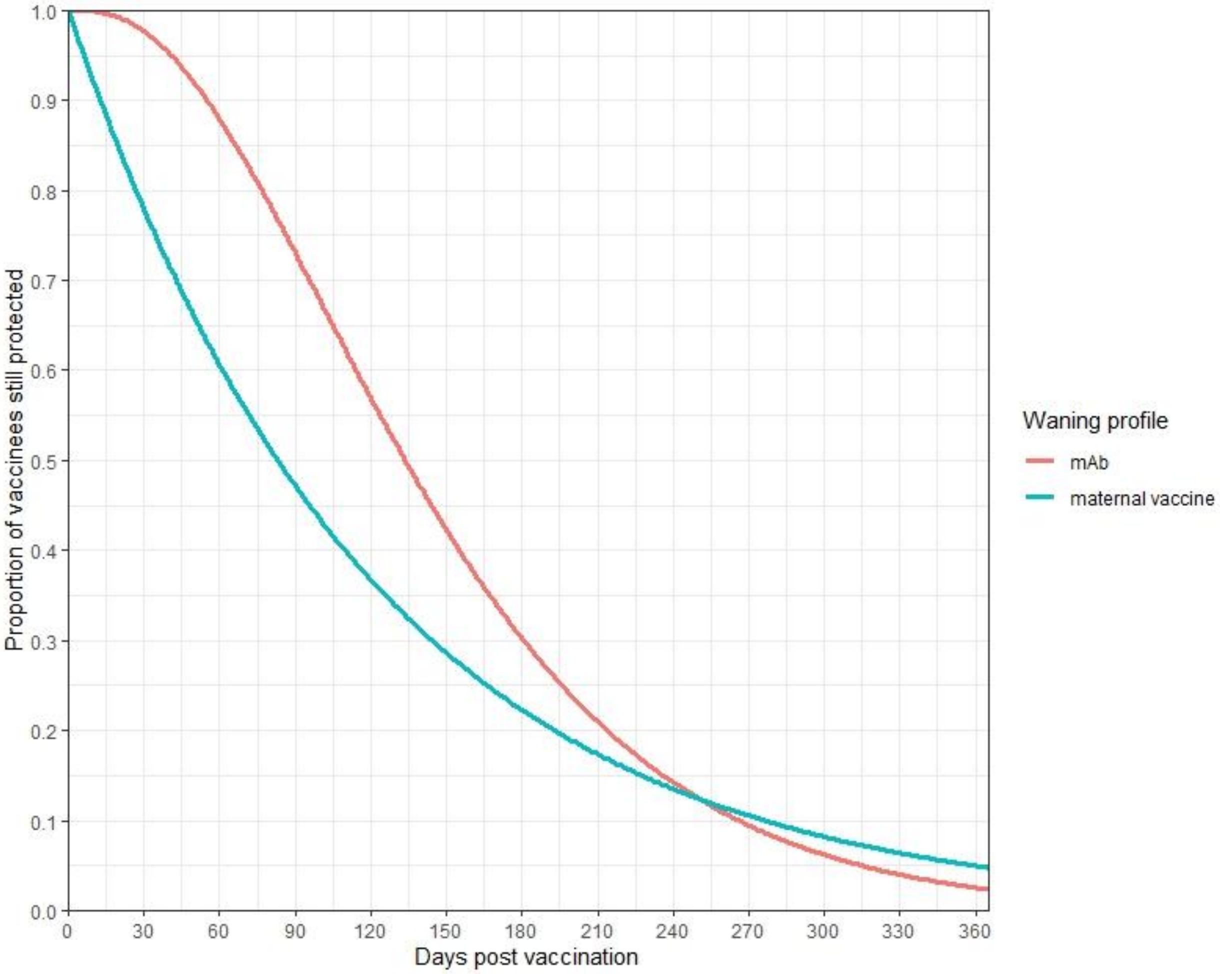


**Figure S6**: Comparison of mAb and maternal vaccine waning protection profiles
